# Did Declines in Adolescent Sadness and Suicidal Ideation Reach Students Reporting Victimization? Youth Risk Behavior Survey, 2019 to 2025

**DOI:** 10.64898/2026.12.08.26369808

**Authors:** Chuka Emezue

## Abstract

**Introduction:** Adolescent sadness and suicidal ideation rose from 2019 to 2021 and then fell through 2025. This study asked whether students who experienced violence shared in the decline and how their gap with other students changed.

**Methods:** Data came from the 2019, 2021, 2023, and 2025 national Youth Risk Behavior Surveys (n = 61,722), analyzed in 2026. Victimization meant a past-year weapon threat at school, bullying at school, electronic bullying, or dating violence. Adjusted survey-weighted models compared change in percentage points and as prevalence ratios. The 2023 to 2025 comparisons were prespecified primary tests; four-cycle analyses were exploratory.

**Results:** Victimization was reported by 31.4% of students in 2019 and 32.7% in 2025. From 2023 to 2025, suicidal ideation fell from 38.3% to 28.5% among victimized students and from 11.9% to 7.8% among other students, a decline 5.4 percentage points larger among victimized students (95% CI=−9.1, −1.7). The difference for persistent sadness (−3.5; 95% CI=−7.3, 0.4) was not significant, nor were 2023 to 2025 changes in relative disparities for either outcome. In exploratory analyses, the absolute gap grew to 2021 and shrank by 2025, but the adjusted prevalence ratio for suicidal ideation rose from 2.70 in 2019 to 3.50 in 2025 (ratio, 1.29; 95% CI=1.08, 1.54), including among students who dated.

**Conclusions:** Students who experienced violence shared in the recent decline in absolute terms. Exploratory analyses suggest that their relative excess prevalence of suicidal ideation was larger in 2025 than in 2019. Surveillance should report both absolute and relative differences.

## INTRODUCTION

Adolescent mental health in the United States worsened through the 2010s and peaked in 2021, when 42% of high school students in the national Youth Risk Behavior Survey (YRBS) reported persistent sadness or hopelessness.^1^ The share fell to 39.7% in 2023 and 33.3% in 2025, and seriously considering suicide fell in parallel.^1–3^ National averages do not show which students shared in this decline.

Violence victimization is one of the most consistent correlates of poor adolescent mental health. Students who are bullied report more depression, self-harm, suicidal ideation, and suicide attempts,^4^ and an umbrella review found that bullying victimization carries the largest attributable burden of adolescent suicidality of any environmental exposure.^5^ Dating violence and peer violence often occur together, and each is associated with suicide attempts.^6^ Among high school students, dating violence victimization is associated with suicidal ideation and attempts.^7,8^ In the 2023 YRBS, peer victimization mediated the association between adverse childhood experiences and suicide attempts,^9^ and hopelessness was the most central indicator in a network of adversities and risks.^10^ Students exposed to several forms of victimization report especially high levels of trauma symptoms.^11^

The link between victimization and distress is well established, but whether students who experience violence shared in the decline after 2021 is not known. The answer matters for prevention for two reasons. Population gains do not necessarily reduce disparities in victimization or its consequences,^12^ and absolute and relative measures of a gap can move in opposite directions when prevalence changes.^13,14^ This study examined whether the 2023 to 2025 declines in persistent sadness and suicidal ideation reached victimized students and how the gap changed on both scales. Two survey cycles cannot show whether a change continues a longer pattern, so the analysis also examined 2019 to 2025, a period that covers the rise to the 2021 peak and the decline that followed.

## METHODS

### Study Sample

This study used the 2019, 2021, 2023, and 2025 national YRBS public use files. The YRBS draws a three-stage cluster sample that represents students in grades 9 through 12 in U.S. public and private schools.^15–18^ Students completed the 2023 and 2025 surveys on tablets,^15,16^ the 2021 survey took place during the COVID-19 pandemic,^18^ and the 2023 sample included an American Indian or Alaska Native supplement that the weights account for.^16^ The files include 13,677 students in 2019, 17,232 in 2021, 20,103 in 2023, and 10,710 in 2025 (Appendix Figure 1). Overall response rates were 60% in 2019, 57.5% in 2021, 35.4% in 2023, and 30.6% in 2025.^15–18^

CDC conducts the YRBS under its institutional review board approval, with anonymous, voluntary participation and parental permission procedures.^15^ This analysis used only the deidentified public use files and involved no contact with participants and no linkage to other data, so it was not human subjects research under Rush University policy. Reporting follows the STROBE guidelines for cross-sectional studies. A statistical analysis plan for the 2023 and 2025 cycles was written after the data were prepared and before any outcome was examined by violence exposure. The plan was not publicly registered. The 2019 and 2021 cycles and school connectedness were added after review of a draft.

### Measures

The primary outcomes were persistent sadness or hopelessness in the past 12 months (feeling so sad or hopeless almost every day for 2 or more weeks in a row that the student stopped doing some usual activities) and seriously considering suicide. Secondary outcomes were making a suicide plan and attempting suicide. Each used the CDC dichotomous variable.

The primary exposure combined four past-year items asked in nearly all schools in every cycle, namely being threatened or injured with a weapon on school property, being bullied on school property, being electronically bullied, and experiencing physical or sexual dating violence. Following the YRBS response options, students who reported not dating were counted as not experiencing dating violence. Students who reported any item were classified as victimized, and those who reported none and answered at least three items were classified as not victimized. This rule classified 294, 449, 1,520, and 125 students as not victimized on the basis of three answered items in 2019, 2021, 2023, and 2025 (1.2% to 7.7% of classified students). In 2023 this was mostly because the weapon item was unanswered. The composite therefore measures reported victimization of four specific kinds, not violence exposure in general, and requiring all four items was examined as a sensitivity analysis. Wording and response options for these items and the outcomes were the same in all four cycles. Past-year sexual violence by anyone was left out of the composite because 22% to 24% of students attended schools that did not ask it. Secondary exposures, each analyzed among students asked the item, were school victimization, electronic bullying, dating violence, sexual violence, ever having witnessed violence in the neighborhood, and frequent parental physical abuse (a parent or other adult in the home hitting or physically hurting the student most of the time or always). School connectedness meant agreeing that one feels close to people at school and was asked of a subsample in 2021, 2023, and 2025.

Covariates were sex, grade, and race and ethnicity. In 2025 a single combined question on race and ethnicity added a Middle Eastern or North African category. Race and ethnicity were grouped as Black, Hispanic, White, Asian, multiracial non-Hispanic, and other, and the White and other groups are not fully comparable across years. Sexual identity was examined as an effect modifier and as an additional covariate.

### Statistical Analysis

All estimates accounted for the survey weights, strata, and primary sampling units, with strata and units nested within survey year. Variances used Taylor series linearization, subgroup estimates used domain estimation, and CIs for prevalence used the logit transformation. The two prespecified primary tests asked whether the 2023 to 2025 change in each primary outcome differed between victimized and other students. Each was estimated as the year by victimization interaction in a survey-weighted linear probability model (Gaussian family, identity link) adjusted for sex, grade, and race and ethnicity (144 primary sampling units in 30 strata; 114 df). The primary models included 29,316 students for sadness and 29,160 for suicidal ideation. Log-link models with a Poisson working variance (quasi-Poisson) and the same terms gave the adjusted prevalence ratio (aPR) for victimization in each year and the ratio of those aPRs. The two scales can disagree. If both groups decline by the same proportion, the group with higher prevalence shows the larger percentage point decline, and as an adverse outcome becomes rarer its prevalence ratio tends to rise while the ratio for the favorable outcome tends to fall.^13^ Both scales are therefore reported, together with the prevalence ratio for not reporting each outcome.

The four cycles were then pooled (254 primary sampling units in 62 strata; 192 df). The pooled models estimated prevalence by year and victimization, year-specific aPRs, differences in change for each interval, and a linear trend in the victimization effect per survey cycle on each scale, with year entered as a categorical term. The trend test was repeated among students who dated. Secondary analyses examined each exposure, the number of exposures, school connectedness, and subgroups by sex, race and ethnicity, and sexual identity, using Wald tests of three-way interactions. Sensitivity analyses varied the exposure definition, the covariates, and the model scale. Only the two primary tests are confirmatory. The four-cycle analyses were added after review of a draft, and they are exploratory, as are all secondary, subgroup, and connectedness analyses. A linear trend across four surveys taken two years apart summarizes average change and does not show a steady path between surveys. Confidence intervals and p values for exploratory analyses are nominal and were not adjusted for multiple comparisons. Appendix Table 1 lists deviations from the plan.

Analyses used Python, version 3.13 (Python Software Foundation, Wilmington, DE), with design-based estimating equations written for this study. The primary, secondary, and trend models were reproduced in R, version 4.5 (R Foundation for Statistical Computing, Vienna, Austria), with the survey package, version 4.5, and agreed to at least the second decimal place (Appendix Table 2). Estimated prevalence of persistent sadness (36.7%, 42.3%, 39.7%, and 33.3%) and suicidal ideation (18.8%, 22.2%, and 20.4% in 2019 through 2023) matched CDC published values.^1–3^ The author wrote and ran the analysis code with a generative AI assistant (Claude, Anthropic), reviewed all code and output, and used the R reproduction as an independent check.

## RESULTS

Table 1 describes the 2023 and 2025 samples. Victimization was reported by 32.1% of students in 2023 and 32.7% in 2025 (change, 0.5 percentage points; 95% CI=−2.6, 3.7). Past-year sexual violence fell from 11.4% to 9.7% (change, −1.6; 95% CI=−3.0, −0.2), and the share of students who dated changed little (58.3% and 59.8%). The mix of victimization types was broadly stable, although the share of victimized students reporting two or more types fell from 47.2% to 42.2% (Appendix Table 10).

**Table 1.**
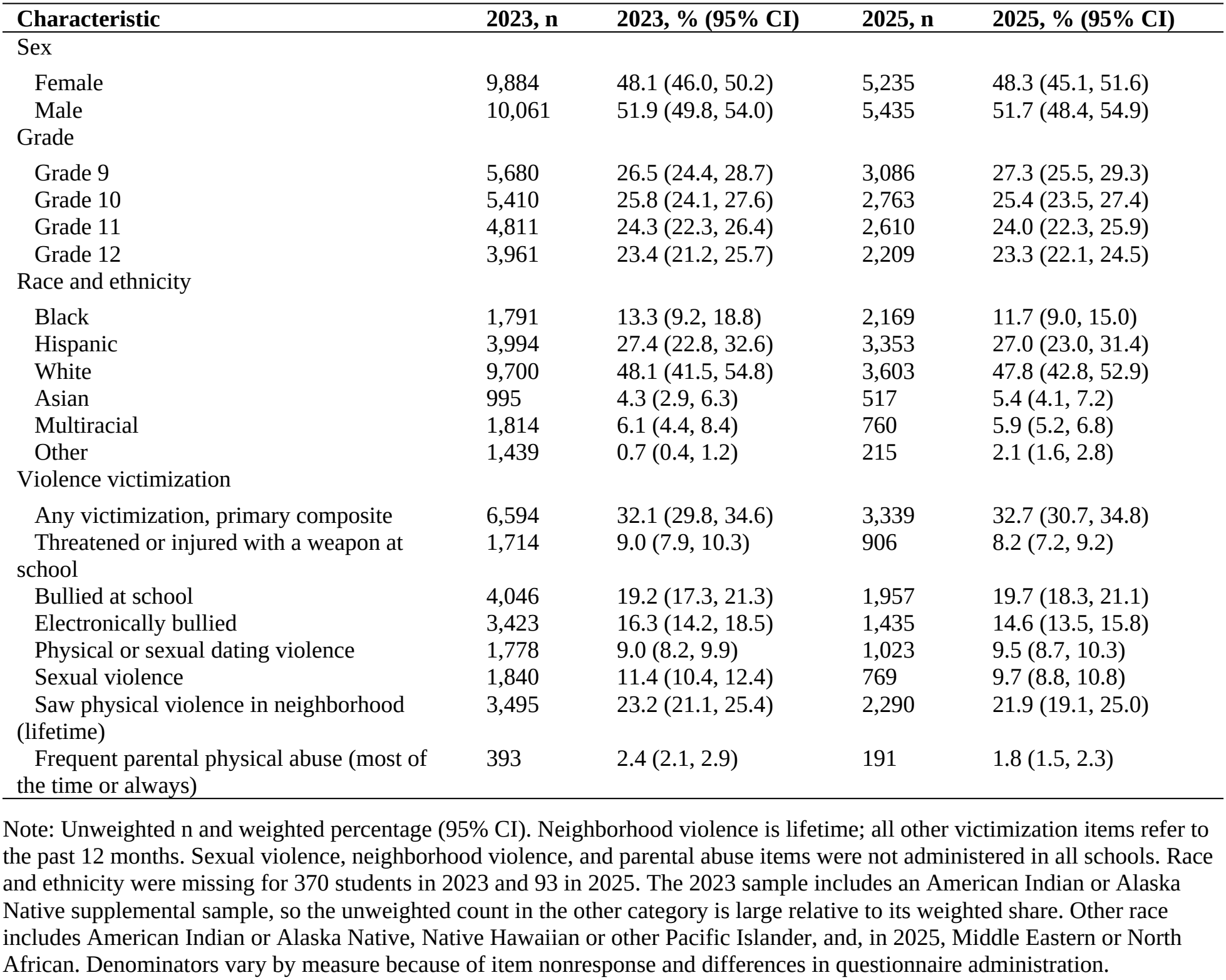
Characteristics of U.S. high school students and prevalence of violence victimization, national Youth Risk Behavior Survey, 2023 and 2025.

Both groups improved (Table 2). Among victimized students, persistent sadness fell from 63.0% to 53.7% (change, −9.3; 95% CI=−12.7, −5.9) and suicidal ideation from 38.3% to 28.5%. Among other students, persistent sadness fell from 29.1% to 23.6% (change, −5.5; 95% CI=−8.6, −2.4) and suicidal ideation from 11.9% to 7.8%. In the primary tests, the adjusted decline in suicidal ideation was 5.4 percentage points larger among victimized students (95% CI=−9.1, −1.7; p=0.005), and the decline in persistent sadness was 3.5 points larger (95% CI=−7.3, 0.4; p=0.08). The suicidal ideation result remains significant at a Bonferroni threshold of 0.025 for two primary tests. Suicide plans and attempts followed similar absolute patterns. Proportionally, victimized students improved less (25.6% vs 34.5% of their 2023 level for suicidal ideation; 14.7% vs 18.9% for sadness). The aPR for persistent sadness was 2.07 (95% CI=1.94, 2.22) in 2023 and 2.19 (95% CI=1.98, 2.42) in 2025, and the aPR for suicidal ideation was 3.08 (95% CI=2.72, 3.49) and 3.50 (95% CI=3.04, 4.03). The ratios of these aPRs (1.06; 95% CI=0.94, 1.19, and 1.13; 95% CI=0.94, 1.37) were not significant and are compatible with anything from a small narrowing to a substantial widening. For the favorable outcome of not reporting each condition, the ratios of prevalence ratios were 1.15 for sadness and 1.10 for suicidal ideation, a different relative pattern.

**Table 2.** Prevalence of mental health and suicide indicators by victimization status, 2023 and 2025, and differences in change on absolute and relative scales.

| **Outcome** | **Group** | **2023 n** | **2023, % (95% CI)** | **2025 n** | **2025, % (95% CI)** | **Change, pp (95% CI)** | **Difference in change, pp (95% CI)** | **aPR for victimization, 2023; 2025** | **Ratio of PRs (95% CI)** |
|---|---|---|---|---|---|---|---|---|---|
| Persistent sadness or hopelessness | None | 13,062 | 29.1 (27.2, 31.0) | 7,200 | 23.6 (21.2, 26.1) | −5.5 (−8.6, −2.4) |  |  |  |
|  | Any | 6,511 | 63.0 (60.2, 65.7) | 3,274 | 53.7 (51.7, 55.7) | −9.3 (−12.7, −5.9) | −3.5 (−7.3, 0.4) | 2.07 (1.94, 2.22); 2.19 (1.98, 2.42) | 1.06 (0.94, 1.19) |
| Seriously considered suicide | None | 12,938 | 11.9 (10.7, 13.2) | 7,193 | 7.8 (6.8, 8.9) | −4.1 (−5.7, −2.5) |  |  |  |
|  | Any | 6,462 | 38.3 (35.1, 41.5) | 3,250 | 28.5 (26.8, 30.2) | −9.8 (−13.4, −6.2) | −5.4 (−9.1, −1.7) | 3.08 (2.72, 3.49); 3.50 (3.04, 4.03) | 1.13 (0.94, 1.37) |
| Made a suicide plan | None | 12,112 | 9.1 (7.9, 10.4) | 6,987 | 6.8 (6.1, 7.6) | −2.3 (−3.7, −0.8) |  |  |  |
|  | Any | 6,006 | 32.3 (28.3, 36.5) | 3,176 | 24.3 (22.3, 26.4) | −8.0 (−12.5, −3.4) | −5.2 (−9.6, −0.9) | 3.34 (2.83, 3.95); 3.44 (3.10, 3.82) | 1.03 (0.85, 1.25) |
| Attempted suicide | None | 12,772 | 4.3 (3.7, 5.1) | 7,072 | 2.6 (2.2, 3.2) | −1.7 (−2.6, −0.8) |  |  |  |
|  | Any | 6,277 | 20.6 (18.3, 23.1) | 3,210 | 14.1 (12.8, 15.7) | −6.5 (−9.3, −3.7) | −4.5 (−7.2, −1.7) | 4.56 (3.80, 5.48); 5.16 (4.27, 6.22) | 1.13 (0.87, 1.46) |

Note: Weighted prevalence with 95% CI and unweighted n. Change is 2025 minus 2023 within each group. Difference in change is the year by victimization interaction from a linear probability model; negative values mean victimized students declined by more percentage points. aPR is the adjusted prevalence ratio for victimization in each year, and the ratio of PRs is their ratio, from a log-link model; values above 1 mean the relative disparity grew. Models are adjusted for sex, grade, and race and ethnicity. Primary tests are the differences in change for persistent sadness (p=0.08) and suicidal ideation (p=0.005). pp, percentage points; PR, prevalence ratio.

The suicidal ideation result ranged from −4.0 to −5.9 percentage points across covariate sets and most exposure definitions (Appendix Table 3). It was smaller among students who dated (−3.2; 95% CI=−6.8, 0.4), and in that group the relative gap grew (ratio of aPRs, 1.23; 95% CI=1.02, 1.47). Adjusting for sexual identity reduced the sadness estimate (−2.2; 95% CI=−5.5, 1.2). The larger decline in suicidal ideation was present among students reporting two or more victimization types (−6.1; 95% CI=−11.6, −0.5; Appendix Table 10), and grouping race and ethnicity consistently across cycles changed no estimate materially (Appendix Table 10).

Figure 1 and Appendix Tables 4 and 5 show the 2019 to 2025 pattern. Victimization was reported by 31.4% of students in 2019 and 28.3% in 2021, when bullying at school fell to 15.0%. Prevalence rose faster among victimized students from 2019 to 2021 (difference in change, 4.4 percentage points for sadness; 95% CI=0.6, 8.3, and 5.6 for suicidal ideation; 95% CI=2.6, 8.7), changed similarly in both groups from 2021 to 2023, and fell faster among victimized students from 2023 to 2025. By 2025 the absolute gap was close to its 2019 size (2019 to 2025 difference in change for suicidal ideation, −1.2; 95% CI=−4.1, 1.7). The relative gap moved differently. In the exploratory four-cycle model, the aPR for suicidal ideation was 2.70 in 2019, 2.76 in 2021, 3.09 in 2023, and 3.50 in 2025 (ratio of aPRs from 2019 to 2025, 1.29; 95% CI=1.08, 1.54; ratio per survey cycle, 1.09; 95% CI=1.03, 1.15). The trend was similar among students who dated (1.07; 95% CI=1.01, 1.13) and when all four victimization items were required (1.09; 95% CI=1.03, 1.15). Requiring all four items also left the primary suicidal ideation estimate nearly unchanged (−5.2; 95% CI=−9.0, −1.4; n = 27,699 vs 29,160; Appendix Table 3). The aPR for persistent sadness changed less (2.01 to 2.20; ratio per cycle, 1.03; 95% CI=1.00, 1.07). The prevalence ratio for not reporting suicidal ideation was 0.75 in 2019 and 0.78 in 2025.

**Figure 1.**
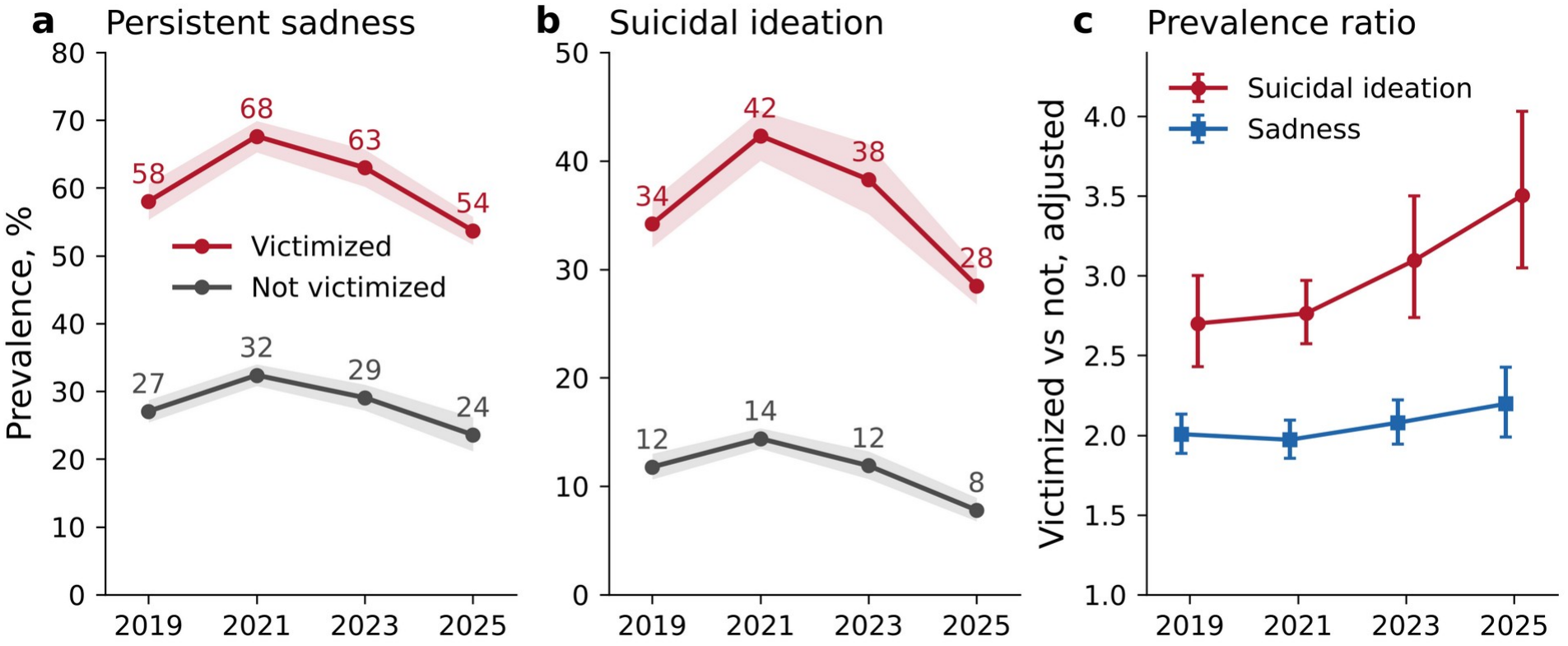
Persistent sadness or hopelessness and seriously considering suicide by past-year violence victimization, and adjusted prevalence ratios, U.S. high school students, 2019 to 2025. (a) Persistent sadness or hopelessness. (b) Seriously considered suicide. (c) Adjusted prevalence ratios comparing victimized with nonvictimized students. Victimization was being threatened or injured with a weapon at school, bullied at school, electronically bullied, or experiencing physical or sexual dating violence. In panels a and b, points are weighted prevalence and bands are 95% CIs. In panel c, prevalence ratios come from one pooled log-link model adjusted for sex, grade, and race and ethnicity, and bars are 95% CIs. The figure was drawn with Python code written with a generative AI assistant, directly from the survey estimates. Source, national Youth Risk Behavior Survey public use files.

School connectedness was lower among victimized students in every year and rose in both groups from 2023 to 2025 (46.0% to 54.2% and 59.9% to 67.7%; difference in change, 1.2; 95% CI=−2.8, 5.2; Appendix Table 6). In this subsample, adjusting for connectedness moved the primary suicidal ideation estimate from −4.1 to −4.0 percentage points, and three-way interactions by connectedness were not significant (sadness, p=0.85; suicidal ideation, p=0.20).

Table 3 and Appendix Tables 7 to 9 report the secondary exposures and subgroups. No test of differences by sex, race and ethnicity, or sexual identity was significant (all p≥0.06), but these tests had limited power, so similar patterns across subgroups cannot be assumed. Two patterns are hypotheses only. Among sexual minority students, persistent sadness declined less among those who were victimized (78.2% to 73.1%) than among those who were not (57.7% to 46.1%). Among the 1.8% of students who reported frequent parental physical abuse, the difference in change in persistent sadness was 15.0 percentage points (95% CI=3.8, 26.2), but it was near zero under a broader definition of any abuse (Table 3; Appendix Table 8).

**Table 3.** Changes from 2023 to 2025 by type of violence exposure.

| **Exposure or subgroup** | **Outcome** | **Unexposed 2023 to 2025, %** | **Exposed 2023 to 2025, %** | **Exposed n, 2023 and 2025** | **Difference in change, pp (95% CI)** | **Ratio of PRs (95% CI)** |
|---|---|---|---|---|---|---|
| School victimization | Sadness | 32.9 to 26.7 | 63.2 to 54.8 | 4,872 and 2,398 | −2.1 (−6.4, 2.2) | 1.07 (0.96, 1.19) |
| School victimization | Suicidal ideation | 14.2 to 9.5 | 39.7 to 30.6 | 4,837 and 2,377 | −4.2 (−8.4, −0.02) | 1.15 (0.95, 1.39) |
| Electronic bullying | Sadness | 33.5 to 28.6 | 71.5 to 61.0 | 3,386 and 1,404 | −4.5 (−9.9, 0.9) | 1.02 (0.92, 1.15) |
| Electronic bullying | Suicidal ideation | 15.2 to 11.1 | 46.3 to 34.1 | 3,365 and 1,393 | −7.7 (−13.3, −2.0) | 1.01 (0.84, 1.23) |
| Dating violence | Sadness | 36.2 to 30.1 | 72.3 to 62.7 | 1,754 and 1,012 | −2.8 (−9.0, 3.5) | 1.06 (0.93, 1.20) |
| Dating violence | Suicidal ideation | 17.3 to 12.1 | 44.7 to 35.9 | 1,742 and 1,007 | −3.1 (−8.7, 2.6) | 1.16 (0.97, 1.40) |
| Sexual violence | Sadness | 34.6 to 29.9 | 72.3 to 63.9 | 1,819 and 764 | −3.6 (−8.8, 1.5) | 1.03 (0.93, 1.13) |
| Sexual violence | Suicidal ideation | 15.5 to 12.0 | 48.6 to 37.8 | 1,812 and 755 | −6.9 (−13.3, −0.6) | 1.00 (0.83, 1.22) |
| Witnessed neighborhood violence | Sadness | 35.4 to 29.0 | 55.0 to 51.5 | 3,448 and 2,261 | 2.9 (−1.6, 7.4) | 1.14 (1.02, 1.27) |
| Witnessed neighborhood violence | Suicidal ideation | 16.5 to 11.7 | 31.9 to 25.6 | 3,409 and 2,252 | −1.0 (−4.8, 2.9) | 1.15 (0.97, 1.37) |
| Frequent parental physical abuse | Sadness | 39.8 to 32.6 | 70.7 to 77.3 | 385 and 184 | 15.0 (3.8, 26.2) | 1.39 (1.17, 1.65) |
| Frequent parental physical abuse | Suicidal ideation | 19.8 to 13.7 | 53.7 to 57.5 | 384 and 181 | 10.5 (−1.8, 22.8) | 1.59 (1.20, 2.12) |

Note: Weighted prevalence. Each exposure is analyzed among students who were asked the item. Difference in change and ratio of PRs are defined as in Table 2 and adjusted for sex, grade, and race and ethnicity. All results in this table are exploratory. Neighborhood violence is lifetime. Frequent parental physical abuse is a parent or other adult in the home hitting or physically hurting the student most of the time or always; see Appendix Table 8 for a broader definition. pp, percentage points; PR, prevalence ratio.

## DISCUSSION

Students who experienced violence shared in the 2023 to 2025 decline in persistent sadness and suicidal ideation, and their suicidal ideation fell by more percentage points than that of other students. The longer view changes how this result reads. The absolute gap widened as prevalence rose to 2021 and narrowed as it fell, ending near its 2019 size. In exploratory analyses, however, the relative excess in suicidal ideation among victimized students was larger at each successive survey, although the 2023 to 2025 change on this scale was not statistically significant.

When two groups start at different levels and both improve, the higher group usually shows the larger percentage point decline. Here the larger absolute decline among victimized students occurred alongside a smaller proportional decline (25.6% vs 34.5% for suicidal ideation), which shows how conclusions about changing disparities depend on the measurement scale. Over the whole period, students who were not victimized fell further below their 2019 level in proportional terms. That is why the relative gap in suicidal ideation grew while the absolute gap returned to where it started. The favorable outcome showed yet another pattern, so no single scale settles whether inequity changed.^13,14^ Youth firearm mortality shows a similar split, with rates falling after 2021 while the Black-to-White ratio widened.^19^

Other findings argue against several alternative explanations. School connectedness rose about equally in both groups, and adjusting for it did not materially change the estimated difference in change within the subsample asked the item. The relative trend held among students who dated, so it does not come from counting nondaters as unexposed. The absolute 2023 to 2025 result was smaller in that group, likely because nondaters are a lower-risk comparison group.^7^ Victimization is strongly associated with distress and suicidality,^4,5,7^ and there was no evidence that it declined, so further population gains may depend partly on reducing it, a hypothesis these data cannot test. The patterns among sexual minority students and students reporting frequent physical abuse at home warrant study but are uncertain, given small groups, multiple comparisons, and sensitivity to definitions.

Students who report bullying or dating violence remained a large, heavily burdened group after the national decline. In 2025, 53.7% of victimized students reported persistent sadness and 28.5% seriously considered suicide. The burden was highest among students reporting several types of victimization, nearly two thirds of whom (64.8%) reported persistent sadness and more than one third of whom (38.9%) seriously considered suicide (Appendix Table 9). Nationally, 28.8% of students with persistent sadness reported an unmet need for counseling or therapy.^2^ Students exposed to violence were more likely than other students to use mental telehealth during the pandemic,^20^ and a digital healthy relationship and safety planning intervention reduced suicide behaviors among adolescents in a randomized trial.^21^ These findings support continued attention to accessible mental health and violence prevention services for adolescents who report victimization.

### Limitations

The YRBS surveys different students in each cycle, so the results describe population patterns and cannot show causal effects. The survey also misses students who were absent or out of school, and declining participation, shifting respondent composition, and the revised 2025 race and ethnicity question may affect comparisons across cycles.^15^ Exposures and outcomes were self-reported at the same time, and the type, severity, and co-occurrence of victimization may have differed across cycles in ways that adjustment for sex, grade, and race and ethnicity does not capture. Some items, including sexual violence, school connectedness, and parental abuse, were not asked of all students. The 2021 survey took place during the pandemic, which likely explains its lower prevalence of bullying at school, and the share of students who dated fell from 66.1% in 2019 to 58.2% in 2021. Gender identity could not be examined because the 2025 public file lacks the item. The analysis plan was not publicly registered, and the four-cycle analyses were added after review of a draft and should be confirmed in future surveys.

## CONCLUSIONS

The 2023 to 2025 decline in adolescent sadness and suicidal ideation reached students who experienced violence. Exploratory analyses suggest, however, that their relative excess in suicidal ideation was larger in 2025 than in 2019. There was no evidence that victimization declined, and the burden on these students remains high. Surveillance reports should show trends for victimized students on both absolute and relative scales.

## Data Availability

All data are publicly available from the Centers for Disease Control and Prevention Youth Risk Behavior Survey data page (https://www.cdc.gov/yrbs/data/index.html). Analysis code is available from the author on request.

## ACKNOWLEDGMENTS

None.

## CRediT authorship contribution statement

Chuka Emezue: Conceptualization, Methodology, Formal analysis, Data curation, Visualization, Writing – original draft, Writing – review and editing.

## Data availability

The YRBS public use files are available from CDC at https://www.cdc.gov/yrbs/data/index.html. Analysis code is available from the author on request.

## Declaration of generative AI and AI-assisted technologies in the manuscript preparation process

During the preparation of this work the author used Claude (Anthropic) in order to write and run analysis code and to draft and edit text. After using this tool, the author reviewed and edited the content as needed and takes full responsibility for the content of the publication.

