## Supplementary Appendix for "Did Declines in Adolescent Sadness and Suicidal Ideation Reach Students Reporting Victimization? Youth Risk Behavior Survey, 2019 to 2025"

#### Appendix Table 1. Deviations from the statistical analysis plan

| Item | Plan | Analysis as reported | Reason |
| --- | --- | --- | --- |
| Parental physical abuse | Listed without a frequency threshold | CDC dichotomization (most of the time or always); any occurrence reported as post hoc | Follows CDC variable; broader definition shown for transparency |
| Race and ethnicity subgroups | Smaller groups pooled where cells are small | Asian, multiracial, and other pooled | Small cells |
| Sexual identity | Not listed | Effect modifier and added covariate | Added after review of a draft |
| Exposure sensitivity analyses | All four items required; sexual violence added | Also daters only, no dating violence, violence-free reference group | Added after review of a draft |
| Favorable-outcome scale and decomposition | Not listed | Reported | Added after review of a draft |
| 2019 and 2021 cycles | Not included | Four-cycle trend analysis | Added after review of a draft to place the primary contrast in context |
| School connectedness | Not listed | Descriptive trend and adjusted primary test | Added after review of a draft |

#### Appendix Table 2. Reproduction of the primary models in the R survey package

| Outcome | Difference in change, study code | Difference in change, R survey | Ratio of PRs, study code | Ratio of PRs, R survey |
|---|---|---|---|---|
| Persistent sadness or hopelessness | −3.48 (−7.35, 0.38) | −3.48 (−7.35, 0.38) | 1.057 (0.938, 1.190) | 1.057 (0.938, 1.190) |
| Seriously considered suicide | −5.38 (−9.10, −1.66) | −5.38 (−9.11, −1.66) | 1.135 (0.943, 1.366) | 1.135 (0.943, 1.366) |
| Made a suicide plan | −5.23 (−9.56, −0.91) | −5.23 (−9.57, −0.90) | 1.028 (0.849, 1.245) | 1.028 (0.849, 1.246) |
| Attempted suicide | −4.47 (−7.20, −1.75) | −4.47 (−7.20, −1.74) | 1.130 (0.872, 1.465) | 1.130 (0.872, 1.465) |

Note: Study code, design-based estimating equations written for this study. R survey, svyglm with gaussian and quasipoisson (log link) families, svydesign with strata and primary sampling units nested within year.

#### Appendix Table 3. Sensitivity analyses for the primary comparisons

| Analysis | Outcome | n | Difference in change, pp (95% CI) | Ratio of PRs (95% CI) |
| --- | --- | --- | --- | --- |
| Primary analysis | Sadness | 29,316 | −3.5 (−7.3, 0.4) | 1.06 (0.94, 1.19) |
| Primary analysis | Suicidal ideation | 29,160 | −5.4 (−9.1, −1.7) | 1.13 (0.94, 1.37) |
| All four victimization items answered | Sadness | 27,827 | −3.1 (−7.0, 0.9) | 1.07 (0.95, 1.21) |
| All four victimization items answered | Suicidal ideation | 27,699 | −5.2 (−9.0, −1.4) | 1.16 (0.95, 1.40) |
| Composite adds sexual violence (schools that asked it) | Sadness | 23,880 | −3.7 (−7.8, 0.4) | 1.05 (0.93, 1.20) |
| Composite adds sexual violence (schools that asked it) | Suicidal ideation | 23,791 | −5.9 (−9.8, −2.0) | 1.10 (0.90, 1.35) |
| Students who dated only | Sadness | 17,201 | −1.5 (−5.5, 2.5) | 1.11 (0.98, 1.26) |
| Composite without dating violence | Sadness | 29,526 | −2.6 (−6.8, 1.5) | 1.06 (0.95, 1.19) |
| Reference group free of all measured violence | Sadness | 16,586 | −1.7 (−6.0, 2.7) | 1.16 (1.00, 1.34) |
| Missing race as a category | Sadness | 29,670 | −3.6 (−7.4, 0.3) | 1.05 (0.94, 1.18) |
| Covariate by year interactions | Sadness | 29,316 | −3.1 (−7.0, 0.9) | 1.06 (0.94, 1.20) |
| Without race and ethnicity adjustment | Sadness | 30,047 | −3.4 (−7.3, 0.4) | 1.06 (0.94, 1.19) |
| Students who dated only | Suicidal ideation | 17,132 | −3.2 (−6.8, 0.4) | 1.23 (1.02, 1.47) |
| Composite without dating violence | Suicidal ideation | 29,367 | −5.2 (−9.2, −1.2) | 1.11 (0.93, 1.33) |
| Reference group free of all measured violence | Suicidal ideation | 16,532 | −4.4 (−8.0, −0.8) | 1.23 (0.98, 1.54) |
| Missing race as a category | Suicidal ideation | 29,474 | −5.2 (−8.9, −1.5) | 1.15 (0.95, 1.38) |
| Covariate by year interactions | Suicidal ideation | 29,160 | −4.9 (−8.6, −1.1) | 1.15 (0.95, 1.39) |
| Without race and ethnicity adjustment | Suicidal ideation | 29,843 | −5.2 (−9.0, −1.5) | 1.15 (0.95, 1.38) |
| Adjusted also for sexual identity | Sadness | 25,407 | −2.2 (−5.5, 1.2) | 1.09 (0.97, 1.22) |
| Adjusted also for sexual identity | Suicidal ideation | 25,328 | −4.0 (−7.0, −1.0) | 1.16 (0.97, 1.39) |
| Unadjusted | Sadness | 30,047 | −3.8 (−7.7, 0.1) | 1.05 (0.93, 1.19) |
| Unadjusted | Suicidal ideation | 29,843 | −5.7 (−9.5, −1.9) | 1.14 (0.94, 1.37) |
| Logistic model, ratio of odds ratios | Sadness | 29,316 | Not applicable | 0.91 (0.75, 1.10) |
| Logistic model, ratio of odds ratios | Suicidal ideation | 29,160 | Not applicable | 1.03 (0.82, 1.29) |
| Favorable outcome (not reporting the outcome), ratio of PRs | Sadness | Same as primary | Not applicable | 1.15 (1.06, 1.25) |
| Favorable outcome (not reporting the outcome), ratio of PRs | Suicidal ideation | Same as primary | Not applicable | 1.10 (1.04, 1.17) |

Note: Rows other than the primary analysis are exploratory. The dating restriction, violence-free reference group, sexual identity adjustment, and favorable-outcome rows were added after review of a draft. The favorable-outcome rows give the ratio of prevalence ratios for not reporting the outcome; values above 1 mean the relative disparity narrowed on that scale.

#### Appendix Table 4. Victimization and mental health indicators by year, 2019 to 2025

| Measure | 2019 | 2021 | 2023 | 2025 |
| --- | --- | --- | --- | --- |
| Any victimization, all students | 31.4 (30.0, 32.8) | 28.3 (27.0, 29.6) | 32.1 (29.8, 34.6) | 32.7 (30.7, 34.8) |
| Bullied at school | 19.5 (18.2, 20.9) | 15.0 (14.1, 15.8) | 19.2 (17.3, 21.4) | 19.7 (18.3, 21.2) |
| Electronically bullied | 15.7 (14.6, 16.9) | 15.9 (15.0, 16.8) | 16.3 (14.2, 18.5) | 14.6 (13.5, 15.8) |
| Weapon threat or injury at school | 7.4 (6.4, 8.5) | 6.6 (5.9, 7.4) | 9.0 (7.9, 10.3) | 8.2 (7.2, 9.2) |
| Dating violence | 8.4 (7.6, 9.3) | 8.0 (7.0, 9.1) | 9.0 (8.2, 9.9) | 9.5 (8.7, 10.3) |
| Persistent sadness, victimized | 58.0 (55.3, 60.6) | 67.6 (65.3, 69.9) | 63.0 (60.2, 65.7) | 53.7 (51.6, 55.7) |
| Persistent sadness, not victimized | 27.1 (25.4, 28.7) | 32.4 (30.8, 34.0) | 29.1 (27.2, 31.0) | 23.6 (21.2, 26.2) |
| Persistent sadness, adjusted PR | 2.01 (1.89, 2.13) | 1.97 (1.86, 2.09) | 2.08 (1.94, 2.22) | 2.20 (1.99, 2.43) |
| Suicidal ideation, victimized | 34.2 (32.0, 36.4) | 42.3 (40.0, 44.6) | 38.3 (35.1, 41.6) | 28.5 (26.8, 30.3) |
| Suicidal ideation, not victimized | 11.8 (10.6, 13.0) | 14.4 (13.5, 15.4) | 11.9 (10.7, 13.2) | 7.8 (6.8, 8.9) |
| Suicidal ideation, adjusted PR | 2.70 (2.43, 3.00) | 2.76 (2.57, 2.97) | 3.09 (2.74, 3.50) | 3.50 (3.05, 4.03) |
| Suicide plan, victimized | 29.2 (26.6, 32.0) | 35.8 (33.3, 38.5) | 32.3 (28.3, 36.5) | 24.3 (22.3, 26.4) |
| Suicide plan, not victimized | 9.7 (8.7, 10.7) | 10.6 (9.5, 11.8) | 9.1 (7.9, 10.4) | 6.8 (6.0, 7.6) |
| Suicide plan, adjusted PR | 2.86 (2.52, 3.26) | 3.23 (2.89, 3.61) | 3.35 (2.85, 3.94) | 3.44 (3.10, 3.82) |
| Suicide attempt, victimized | 18.5 (16.2, 21.1) | 23.0 (20.9, 25.2) | 20.6 (18.3, 23.1) | 14.1 (12.7, 15.7) |
| Suicide attempt, not victimized | 4.4 (3.7, 5.4) | 5.2 (4.5, 5.9) | 4.3 (3.7, 5.1) | 2.6 (2.2, 3.2) |
| Suicide attempt, adjusted PR | 3.89 (3.12, 4.86) | 4.28 (3.64, 5.03) | 4.57 (3.83, 5.46) | 5.15 (4.27, 6.21) |
| Analytic n, persistent sadness | 13421 | 16961 | 19863 | 10483 |

Note: Weighted prevalence with logit 95% CI among all students with known victimization status, including those missing a covariate. Adjusted PR is the prevalence ratio for any victimization in each year from one pooled log-link model adjusted for sex, grade, and race and ethnicity, fitted in the adjusted analytic sample (Appendix Figure 1). The 2021 survey was fielded during the COVID-19 pandemic.

#### Appendix Table 5. Differences in change between victimized and nonvictimized students by interval, 2019 to 2025

| Outcome | Interval | Difference in change, pp (95% CI) | p | Ratio of PRs (95% CI) | p |
|---|---|---|---|---|---|
| Persistent sadness | 2019 to 2021 | 4.4 (0.6, 8.3) | 0.024 | 0.98 (0.90, 1.07) | 0.674 |
| Persistent sadness | 2021 to 2023 | −0.6 (−4.5, 3.4) | 0.776 | 1.05 (0.97, 1.15) | 0.237 |
| Persistent sadness | 2023 to 2025 | −3.5 (−7.3, 0.4) | 0.077 | 1.06 (0.94, 1.19) | 0.360 |
| Persistent sadness | 2021 to 2025 | −4.1 (−8.0, −0.1) | 0.043 | 1.12 (0.99, 1.25) | 0.064 |
| Persistent sadness | 2019 to 2025 | 0.1 (−3.7, 3.9) | 0.942 | 1.09 (0.97, 1.23) | 0.138 |
| Persistent sadness | Linear trend per cycle | 0.2 (−1.0, 1.4) | 0.748 | 1.03 (0.997, 1.068) | 0.070 |
| Persistent sadness | Linear trend per cycle (daters only) | 0.6 (−0.8, 2.0) | 0.374 | 1.03 (0.99, 1.07) | 0.105 |
| Suicidal ideation | 2019 to 2021 | 5.6 (2.6, 8.7) | <0.001 | 1.02 (0.90, 1.16) | 0.703 |
| Suicidal ideation | 2021 to 2023 | −1.2 (−5.1, 2.7) | 0.548 | 1.12 (0.98, 1.29) | 0.106 |
| Suicidal ideation | 2023 to 2025 | −5.4 (−9.1, −1.7) | 0.005 | 1.13 (0.94, 1.37) | 0.178 |
| Suicidal ideation | 2021 to 2025 | −6.7 (−9.5, −3.8) | <0.001 | 1.27 (1.08, 1.48) | 0.004 |
| Suicidal ideation | 2019 to 2025 | −1.2 (−4.1, 1.7) | 0.406 | 1.29 (1.08, 1.54) | 0.005 |
| Suicidal ideation | Linear trend per cycle | −0.2 (−1.3, 0.9) | 0.702 | 1.09 (1.03, 1.15) | 0.002 |
| Suicidal ideation | Linear trend per cycle (daters only) | −0.0 (−1.2, 1.2) | 0.999 | 1.07 (1.01, 1.13) | 0.015 |
| Suicide plan | 2019 to 2021 | 5.7 (2.0, 9.4) | 0.003 | 1.13 (0.95, 1.34) | 0.160 |
| Suicide plan | 2021 to 2023 | −2.1 (−6.7, 2.5) | 0.372 | 1.04 (0.85, 1.26) | 0.722 |
| Suicide plan | 2023 to 2025 | −5.2 (−9.6, −0.9) | 0.018 | 1.03 (0.85, 1.25) | 0.772 |
| Suicide plan | 2021 to 2025 | −7.4 (−10.4, −4.3) | <0.001 | 1.06 (0.91, 1.24) | 0.424 |
| Suicide plan | 2019 to 2025 | −1.7 (−5.0, 1.6) | 0.309 | 1.20 (1.02, 1.42) | 0.033 |
| Suicide plan | Linear trend per cycle | −0.5 (−1.7, 0.8) | 0.465 | 1.06 (1.001, 1.131) | 0.047 |
| Suicide attempt | 2019 to 2021 | 3.7 (0.5, 6.9) | 0.023 | 1.10 (0.84, 1.46) | 0.478 |
| Suicide attempt | 2021 to 2023 | −1.2 (−4.3, 1.8) | 0.427 | 1.07 (0.84, 1.36) | 0.571 |
| Suicide attempt | 2023 to 2025 | −4.5 (−7.2, −1.7) | 0.002 | 1.13 (0.87, 1.46) | 0.352 |
| Suicide attempt | 2021 to 2025 | −5.8 (−8.3, −3.3) | <0.001 | 1.20 (0.93, 1.54) | 0.159 |
| Suicide attempt | 2019 to 2025 | −2.2 (−5.0, 0.6) | 0.128 | 1.32 (0.98, 1.77) | 0.068 |
| Suicide attempt | Linear trend per cycle | −0.7 (−1.7, 0.3) | 0.174 | 1.09 (0.99, 1.20) | 0.071 |

Note: Difference in change is the period by victimization interaction from a survey-weighted linear probability model; the ratio of PRs is from a quasi-Poisson log-link model; both are adjusted for sex, grade, and race and ethnicity. Only the 2023 to 2025 differences in change (percentage point scale) for sadness and suicidal ideation were prespecified primary tests. The 2023 to 2025 ratios of PRs and all other rows, including the pooled four-cycle contrasts and linear trends, are exploratory, and their p values are nominal. Linear trend rows give the change in the victimization effect per two-year cycle. Bounds that round to 1.00 are shown to three decimals. pp, percentage points; PR, prevalence ratio.

### Appendix Table 6. School connectedness by victimization, 2021 to 2025, and the primary tests within the connectedness subsample

| Measure | 2021 | 2023 | 2025 |
|---|---|---|---|
| Feels close to people at school, all students | 61.5 (59.0, 63.9) | 55.3 (52.8, 57.8) | 63.2 (60.7, 65.5) |
| Feels close to people at school, victimized | 51.7 (48.6, 54.8) | 46.0 (43.5, 48.6) | 54.2 (51.1, 57.2) |
| Feels close to people at school, not victimized | 65.4 (62.1, 68.5) | 59.9 (57.0, 62.7) | 67.7 (65.0, 70.3) |
| Analytic n | 9369 | 11177 | 9421 |
| Difference in change, victimized minus not victimized | Estimate (95% CI) | p | n |
| School connectedness, 2023 to 2025 | 1.2 (−2.8, 5.2) | 0.546 | 20161 |
| School connectedness, 2021 to 2025 | 0.5 (−4.7, 5.7) | 0.847 | 18144 |
| Persistent sadness, connectedness subsample | −3.3 (−7.5, 0.9) | 0.124 | 20005 |
| Persistent sadness, adjusted for connectedness | −3.1 (−7.2, 0.9) | 0.125 | 20005 |
| Persistent sadness, connected students | −3.7 (−8.9, 1.5) | 0.162 | 11370 |
| Persistent sadness, not connected students | −2.9 (−8.4, 2.6) | 0.298 | 8635 |
| Suicidal ideation, connectedness subsample | −4.1 (−7.8, −0.4) | 0.032 | 19931 |
| Suicidal ideation, adjusted for connectedness | −4.0 (−7.7, −0.3) | 0.035 | 19931 |
| Suicidal ideation, connected students | −5.7 (−10.5, −0.9) | 0.020 | 11350 |
| Suicidal ideation, not connected students | −0.5 (−6.5, 5.6) | 0.877 | 8581 |

Note: Weighted prevalence with logit 95% CI. School connectedness was asked of a subsample of students in 2021, 2023, and 2025 and was not asked in 2019. Differences in change are year by victimization interactions from linear probability models adjusted for sex, grade, and race and ethnicity. Three-way interaction p values by connectedness, sadness 0.85 and suicidal ideation 0.20. All results are exploratory. pp, percentage points.

#### Appendix Table 7. Changes from 2023 to 2025 by victimization status within subgroups, with heterogeneity tests

| Subgroup | Outcome | Not victimized 2023 to 2025, % | Victimized 2023 to 2025, % | Victimized n, 2023 and 2025 | Difference in change, pp (95% CI) | Ratio of PRs (95% CI) |
| --- | --- | --- | --- | --- | --- | --- |
| Sex (heterogeneity p, additive 0.09; relative 0.06) | Sadness | | | | | |
| Female | Sadness | 41.1 to 32.0 | 73.2 to 64.0 | 3,619 and 1,739 | −0.3 (−5.5, 5.0) | 1.12 (0.97, 1.29) |
| Male | Sadness | 19.2 to 16.6 | 50.2 to 41.7 | 2,675 and 1,487 | −6.1 (−11.4, −0.8) | 0.95 (0.82, 1.11) |
| Race and ethnicity (heterogeneity p, additive 0.29; relative 0.38) | Sadness | | | | | |
| White | Sadness | 25.7 to 20.3 | 62.3 to 53.1 | 3,309 and 1,191 | −3.1 (−9.4, 3.2) | 1.10 (0.88, 1.38) |
| Black | Sadness | 32.3 to 27.6 | 61.1 to 48.8 | 467 and 622 | −7.5 (−17.1, 2.0) | 0.94 (0.73, 1.20) |
| Hispanic | Sadness | 32.9 to 27.6 | 65.0 to 59.3 | 1,164 and 949 | 0.5 (−5.4, 6.4) | 1.11 (0.97, 1.27) |
| Asian, multiracial, or other | Sadness | 27.7 to 23.4 | 61.7 to 49.6 | 1,354 and 464 | −8.3 (−18.4, 1.7) | 0.94 (0.73, 1.20) |
| Sexual identity (heterogeneity p, additive 0.08; relative 0.24) | Sadness | | | | | |
| Heterosexual | Sadness | 23.1 to 19.9 | 54.1 to 46.5 | 3,682 and 2,174 | −4.2 (−8.4, −0.1) | 1.00 (0.87, 1.16) |
| Lesbian, gay, bisexual, or another identity | Sadness | 57.7 to 46.1 | 78.2 to 73.1 | 1,560 and 712 | 6.1 (−3.8, 15.9) | 1.16 (0.98, 1.38) |
| Sex (heterogeneity p, additive 0.64; relative 0.13) | Suicidal ideation | | | | | |
| Female | Suicidal ideation | 16.9 to 10.1 | 44.0 to 33.0 | 3,584 and 1,723 | −4.4 (−9.2, 0.4) | 1.24 (1.02, 1.51) |
| Male | Suicidal ideation | 7.5 to 5.9 | 30.7 to 23.4 | 2,662 and 1,480 | −5.7 (−10.8, −0.5) | 0.97 (0.71, 1.32) |
| Race and ethnicity (heterogeneity p, additive 0.37; relative 0.07) | Suicidal ideation | | | | | |
| White | Suicidal ideation | 11.7 to 6.8 | 39.6 to 29.6 | 3,291 and 1,183 | −4.7 (−10.0, 0.5) | 1.32 (0.97, 1.79) |
| Black | Suicidal ideation | 14.6 to 7.9 | 34.3 to 22.8 | 461 and 616 | −4.6 (−10.7, 1.5) | 1.24 (0.89, 1.74) |
| Hispanic | Suicidal ideation | 10.5 to 8.1 | 36.3 to 30.4 | 1,160 and 944 | −3.1 (−8.9, 2.7) | 1.11 (0.85, 1.43) |
| Asian, multiracial, or other | Suicidal ideation | 10.6 to 10.6 | 37.6 to 25.9 | 1,334 and 460 | −11.9 (−20.2, −3.6) | 0.68 (0.46, 1.00) |
| Sexual identity (heterogeneity p, additive 0.08; relative 0.09) | Suicidal ideation | | | | | |
| Heterosexual | Suicidal ideation | 7.6 to 6.1 | 27.7 to 21.7 | 3,669 and 2,159 | −4.3 (−7.6, −1.1) | 1.00 (0.79, 1.26) |
| Lesbian, gay, bisexual, or another identity | Suicidal ideation | 30.6 to 19.3 | 54.3 to 45.7 | 1,546 and 709 | 2.4 (−4.8, 9.6) | 1.32 (1.05, 1.67) |

Note: Exposure is any victimization (primary composite). Heterogeneity p values are from Wald tests of the year by victimization by subgroup terms on the additive (linear probability) and relative (log-link) scales. Models are adjusted for sex, grade, and race and ethnicity except for the stratifying variable. All results are exploratory.

#### Appendix Table 8. Parental physical abuse, CDC definition and broader post hoc definition

| Definition | Outcome | Unexposed 2023 to 2025, % | Exposed 2023 to 2025, % | Exposed n, 2023 and 2025 | Difference in change, pp (95% CI) | Ratio of PRs (95% CI) |
| --- | --- | --- | --- | --- | --- | --- |
| Frequent (most of the time or always), CDC definition | Sadness | 39.8 to 32.6 | 70.7 to 77.3 | 385 and 184 | 15.0 (3.8, 26.2) | 1.39 (1.17, 1.65) |
| Frequent (most of the time or always), CDC definition | Suicidal ideation | 19.8 to 13.7 | 53.7 to 57.5 | 384 and 181 | 10.5 (−1.8, 22.8) | 1.59 (1.20, 2.12) |
| Any (rarely or more), post hoc | Sadness | 32.3 to 26.5 | 58.1 to 51.2 | 4,490 and 2,569 | 0.1 (−4.6, 4.8) | 1.11 (0.98, 1.25) |
| Any (rarely or more), post hoc | Suicidal ideation | 14.3 to 9.2 | 34.1 to 27.9 | 4,431 and 2,555 | 0.1 (−3.8, 4.1) | 1.33 (1.04, 1.70) |

Note: In 2025, students reporting frequent abuse were present in 42 of 51 primary sampling units that asked the item. Korn–Graubard 95% CIs for persistent sadness among students reporting frequent abuse were 62.5 to 78.1 in 2023 and 67.8 to 85.1 in 2025.

#### Appendix Table 9. Prevalence by number of victimization types, 2023 and 2025

| Outcome | Victimization types | 2023 n | 2023, % (95% CI) | 2025 n | 2025, % (95% CI) |
| --- | --- | --- | --- | --- | --- |
| Sadness | None | 13,062 | 29.1 (27.2, 31.0) | 7,200 | 23.6 (21.2, 26.1) |
| Sadness | One type | 3,349 | 53.2 (50.3, 56.1) | 1,894 | 45.6 (43.1, 48.0) |
| Sadness | Two or more types | 3,061 | 73.9 (69.6, 77.7) | 1,372 | 64.8 (61.7, 67.8) |
| Suicidal ideation | None | 12,938 | 11.9 (10.7, 13.2) | 7,193 | 7.8 (6.8, 8.9) |
| Suicidal ideation | One type | 3,321 | 28.3 (25.5, 31.2) | 1,882 | 20.9 (18.9, 23.0) |
| Suicidal ideation | Two or more types | 3,042 | 49.6 (45.6, 53.5) | 1,361 | 38.9 (35.6, 42.4) |

Note: Descriptive, unadjusted estimates. Weighted prevalence with logit 95% CI and unweighted n among students with known victimization status and a known outcome, including those missing a covariate, so counts differ from the adjusted analytic samples in Table 2 and Appendix Figure 1. Victimization types are the four items in the primary composite.

#### Appendix Table 10. Victimization types reported, by survey cycle, 2019 to 2025

| Measure | 2019, % (95% CI) | 2021, % (95% CI) | 2023, % (95% CI) | 2025, % (95% CI) |
| --- | --- | --- | --- | --- |
| Threatened or injured with a weapon at school | 7.4 (6.4, 8.4) | 6.6 (5.9, 7.3) | 9.0 (7.9, 10.3) | 8.2 (7.2, 9.2) |
| Bullied at school | 19.5 (18.2, 20.9) | 15.0 (14.1, 15.8) | 19.2 (17.3, 21.3) | 19.7 (18.3, 21.1) |
| Electronically bullied | 15.7 (14.6, 16.8) | 15.9 (15.0, 16.7) | 16.3 (14.2, 18.5) | 14.6 (13.5, 15.8) |
| Physical or sexual dating violence | 8.4 (7.6, 9.3) | 8.0 (7.1, 9.1) | 9.0 (8.2, 9.9) | 9.5 (8.7, 10.3) |
| Any of the 4 types | 31.4 (30.0, 32.8) | 28.3 (27.0, 29.6) | 32.1 (29.8, 34.6) | 32.7 (30.7, 34.8) |
| Exactly 1 type | 17.5 (16.5, 18.5) | 16.1 (15.1, 17.2) | 17.0 (16.0, 18.0) | 18.9 (17.6, 20.2) |
| 2 or more types | 13.9 (12.9, 15.0) | 12.2 (11.5, 12.9) | 15.2 (13.5, 17.1) | 13.8 (12.6, 15.1) |
| 2 or more types, among victimized students | 44.4 (41.9, 46.9) | 43.0 (41.0, 45.0) | 47.2 (44.4, 50.0) | 42.2 (39.9, 44.6) |

Note: Weighted prevalence with logit 95% CI among all students with known victimization status (unweighted n 13,300 to 19,902 per cell; 3,339 to 6,594 for the last row). Dating violence is counted as absent among students who did not date. Students missing an item are counted as not reporting it in the type counts. In models of the 2023 to 2025 difference in change adjusted for sex, grade, and race and ethnicity, the difference for suicidal ideation was −3.3 percentage points (95% CI, −6.7 to 0.1) for students reporting one type versus none and −6.1 (95% CI, −11.6 to −0.5) for two or more types versus none; for persistent sadness, −2.2 (95% CI, −6.4 to 1.9) and −3.0 (95% CI, −8.5 to 2.6). Grouping race and ethnicity as Black, Hispanic, White, and all other changed the primary differences in change by no more than 0.03 percentage points and left the 2019 to 2025 ratio of aPRs for suicidal ideation unchanged. These analyses were added after an external review and are exploratory.

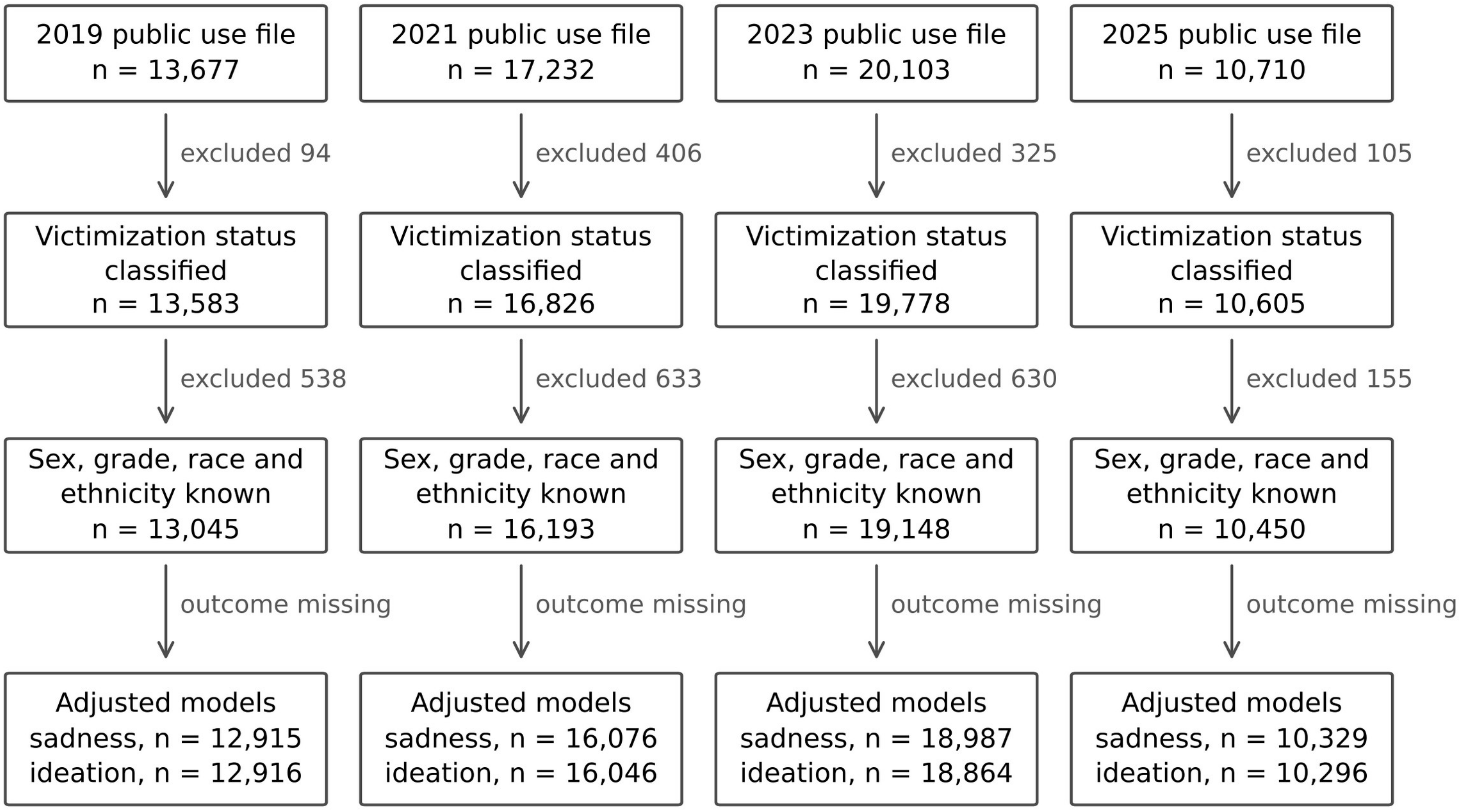


Appendix Figure 1. Sample flow from each national Youth Risk Behavior Survey public use file to the adjusted analytic samples, 2019 to 2025. Victimization status was classified when a student reported any of the four items or answered at least three of them.
